# Federated statistics: Evaluation of federated regression methodologies in a simulation study based on national registry data

**DOI:** 10.64898/2026.12.18.26370934

**Authors:** Benjamin Beygi, Zehra Nazar, Ahmed Haydar Sameer, Alice Alonso Dubost, Victor Gabriel El-Hajj, Rahul Raj, Clemens Weber, David Werner, Mikkel Mylius Rasmussen, David Kocemba, Tobias Overmark, Mikkel Østerheden Andersen, Nils Danner, Nikolai Klimko, Jukka Huttunen, Jarkko Halme, Tiit Mathiesen, Björn Knutsson, Anna MacDowall, Paul Gerdhem, Carole Marxer, Erik Edström, Adrian Elmi-Terander, Victor E. Staartjes

**Author notes:** **Corresponding Author** Victor E. Staartjes, MD, PhD Augmented Neurosurgery Lab, Department of Clinical Neuroscience Karolinska Institutet, Stockholm, Sweden.

## Abstract

**Importance:** Multicenter studies are increasingly limited by difficulties in sharing individual patient-level data (IPLD). Federated statistics share only summary-level data computed at each center, such as counts, sums or likelihood gradients, never IPLD. This enables smooth multicenter collaborations without the need to share IPLD. Many federated approaches for generalized linear models (GLMs) have not been evaluated in clinical registry data.

**Objective:** To evaluate whether federated methods for GLMs reproduce centralized estimates.

**Design, Setting, and Participants:** We simulated a federated analysis using Swedish Spine Registry data. Of 22,375 cervical spine procedures, 8,931 patients with anterior cervical discectomy and fusion were eligible from 2006 to 2024.

**Exposures:** We compared a centralized analysis with six different federated GLM methods: inverse-variance meta-analysis (M1), one-shot Newton (M2), iterative and exact distributed Newton (M3 and M3b), alternating direction method of multipliers consensus (M4), and surrogate likelihood (M5). For linear regression, we additionally evaluated exact sufficient statistics (M6).

**Main Outcomes and Measures:** Agreement with the centralized estimates, measured as the largest absolute coefficient difference, and the number of communication rounds. Logistic regression targeted the minimum clinically important difference (≥50% less arm pain on the numeric rating scale) at 12 months. Linear regression modeled arm pain at 12 months. Age and sex were the covariates.

**Results:** A total of 4,495 patients with complete data in 23 centers were analyzed (mean age, 51.5 years; 46.5% female). All federated basic statistics matched the centralized results to machine precision (identical up to rounding error). M3 and M3b (logistic regression, 4 rounds) and M6 (linear regression, 1 round) also matched the centralized models to machine precision. M1 and M2 deviated slightly (largest difference, 0.049 and 0.055). M4 approached the centralized estimate once age and sex were standardized, but needed 286 (logistic) and 606 (linear) rounds. M5 was unreliable and depended strongly on which center served as surrogate center.

**Conclusions:** In this simulation study, iterative distributed Newton (logistic regression) and exact sufficient statistics (linear regression) reproduced the centralized estimates to machine precision in 4 rounds and 1 round, respectively. These findings support employing these two federated statistical methods for privacy-conscious multicenter research.

## Introduction

Multicenter studies increase statistical power, allow subgroup analyses, and show variation between centers. Sharing individual patient-level data across institutions or countries is strictly regulated. Under the General Data Protection Regulation (GDPR), processing health data for research requires a legal basis and safeguards,^1^ and consent, one such basis, is often impractical for registries with thousands of patients.^2^

Federated statistics may avoid this barrier by analyzing data across centers without transferring individual patient-level data. Each center processes its own patients locally and shares only summary-level data, such as sums or likelihood gradients, with a coordinator. The coordinator combines these summaries to calculate descriptive statistics or fit regression models that aim to reproduce the results of a centralized analysis of all patients’ data. ^3–7^ The simplest federated approach, meta-analysis, averages each center’s final estimates and therefore only approximates that result. Federated statistics also differ from federated learning, which mainly trains prediction models such as neural networks by repeatedly exchanging model updates,^8–11^ whereas federated statistics cover descriptive statistics, hypothesis tests and regression models.

Networks such as Observational Health Data Sciences and Informatics^12^ and the Data Analysis and Real World Interrogation Network^13^ show that distributed networks work at scale. Still, a recent scoping review noted that the assumptions of distributed methods for generalized linear models (GLMs) are rarely discussed.^14^ Few studies have compared these methods, including logistic and linear regression, with centralized analysis of real multicenter registry data. Because centers differ in size and outcome rates, it remains unclear which methods best reproduce centralized estimates in practice.

Using real-world data from the Swedish Spine Registry (SweSpine), this study aimed to determine whether federated GLMs can reproduce centralized estimates when data remain distributed across centers. Specifically, we compared six federated GLM methods with centralized analyses. The primary outcomes were the numerical agreement between federated and centralized estimates, assessed in terms of whether differences were limited to machine precision (differences attributable only to computer rounding error), and the number of communication rounds required for convergence. Secondary outcomes included sources of deviation from centralized estimates, and the applicability of different methods to logistic and linear regression.

## Methods

### Statistical Framework

Federated statistics differ in what each center computes, and how often it communicates with the coordinator. For linear regression, centers can share sufficient statistics, compact summaries of the covariates and the outcome that contain all the information needed to reproduce the centralized estimates.^14,15^ For logistic regression and other non-Gaussian GLMs, summaries shared once are not enough, because the estimating equations depend on the coefficients themselves. Instead, each center computes the gradient and Hessian of its log-likelihood at a common parameter value. The coordinator sums these, updates the coefficients and repeats until convergence, reaching the same maximum likelihood estimate (MLE) as the centralized analysis.^6,7^

### Data Source and Study Population

SweSpine is a national quality registry.^16^ It collects patient-reported outcomes before surgery and at 1, 2, 5 and 10 years, including numeric rating scale (NRS) for arm and neck pain (0 to 10), the Neck Disability Index (NDI) and EuroQol 5-dimension questionnaire.^17,18^ We included procedures from January 2006 to December 2024.

For our simulation study, we included adults who underwent anterior cervical discectomy and fusion (ACDF) for degenerative cervical radiculopathy or myelopathy without additional procedures. For patients who underwent more than one ACDF, only the first was included. Patients required complete data on age, sex, and preoperative and 12-month NRS arm pain. Patients with a baseline NRS arm pain score of 0 were excluded, because a relative change cannot be calculated. Centers with fewer than 20 patients with complete data were excluded due to unstable local estimates and risk of reidentification from shared gradients.^6,19^ Of 8,931 eligible patients across 31 centers, 4,495 patients in 23 centers were included in the analysis (**eFigure 1**).

### Outcome Measures

For logistic regression, the outcome was achievement of the minimum clinically important difference (MCID) in NRS arm pain at 12 months, defined as a reduction of at least 50% from the preoperative score.^18^ For linear regression, the outcome was NRS arm pain at 12 months. We used complete case analysis without imputation (missing data per center in **eTable 1**). For the sake of our simulation study, we included age and sex as covariates in the models.

### Simulated Federated Study

The dataset was split by center, and each simulated center could access only its own patients. Each center returned only the summary-level data required by the respective method, and the coordinator combined them without any exchange of individual patient data. As reference, we fitted the same models to the pooled individual patient data from all centers (centralized analysis). All computations were performed in a single R environment (version 4.5.1).^20^ Figures were produced using ggplot2.

### Federated Generalized Linear Models

We compared six federated methods (M1 to M6) with the centralized GLM. All models included an intercept, age and male sex.

#### M1: Inverse-Variance Meta-Analysis (logistic and linear)

M1 treats each center as a separate study, as in a conventional fixed-effect meta-analysis. ^21^ Each center *k* = 1 *,…, K* fits the GLM to its own patients and sends its estimate *β̂ _k_* with standard error *SE_k_* to the coordinator in a single communication round. The coordinator weights each estimate by the inverse of its variance, *w_k_*, to obtain the meta-analytic estimate *β̂ _meta_*

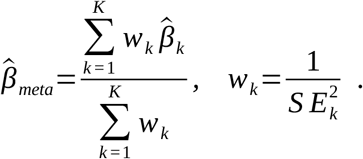

The standard error of this meta-analytic estimate is

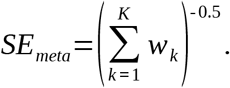

M1 applies to both regression types because every GLM gives local estimates and standard errors. However, M1 combines final estimates rather than summary-level data. When centers differ, the result is a weighted average of different local effects and not the centralized MLE.^22^

#### M2: One-Shot Federated Newton (logistic only)

M2 approximates the centralized estimates in a single communication round. Each center *k* = 1 *,…, K* evaluates the gradient ∇ *l_k_* ( 0 ) and Hessian ∇^2^ *l_k_* ( 0 ) of its local log-likelihood *l_k_* ( *β* ), at *β* = 0 and sends them to the coordinator, which sums them:

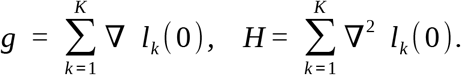

The coordinator then takes one Newton step, *β̂_OS_* = - *H* ^-1^ *g*. Starting at *β* = 0 avoids a pilot estimate but places the step away from the MLE.^14^ This produces a small error, mostly in the intercept, when the outcome is very common or very rare. M2 applies to logistic regression only, since one Newton step is already exact for linear regression (M6).

#### M3: Iterative Distributed Newton-IRLS (logistic only)

M3 repeats the Newton step over several rounds. In each round, the coordinator sends the current estimate *β*^(*t*)^ to all centers. Each center returns the gradient and Hessian of its local log-likelihood at *β*^(*t*)^ denoted as ∇ *l_k_* ( *β*^(*t*)^) and ∇^2^ *l_k_* ( *β*^(*t*)^), and the coordinator updates the estimate

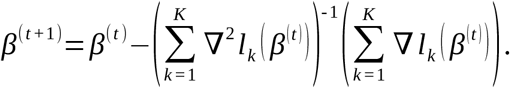

Iteration stops when

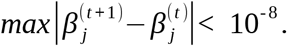

This is a distributed version of IRLS and converges to the centralized MLE. ^6,7,14^ Like M2, it is used for logistic regression only and each round sends one gradient vector and one Hessian matrix per center.

#### M3b: Exact Distributed Newton (logistic only)

M3b uses the same Newton steps as M3 but stops when the norm of the summed score (gradient) is below 10 ⁻⁸ or the summed log-likelihood changes by less than 10^-10^. M3b also reports cluster-robust (CR1) standard errors, which account for patients at the same center being more alike than the covariates explain.^23^ We used M3b as the main benchmark for logistic regression, because such standard errors suit multicenter registry data. M3 and M3b give identical coefficients and differ only in their stopping rule and standard errors.

#### M4: Federated Alternating Direction Method of Multipliers Consensus (logistic and linear)

M4 achieves consensus by penalizing each center for deviating from a shared estimate. We implemented the global consensus form of the alternating direction method of multipliers (ADMM).^5^ Each center *k* = 1 *,…, K* maintains a local parameter *β_k_*, a dual variable *u_k_*, and the coordinator maintains the shared estimate *z*. Each iteration (one communication round) has three steps:

i. centers update *β_k_* by minimizing their local augmented Lagrangian

ii. the global parameter *z* is updated by the coordinator using the local parameters and dual variables

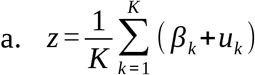

iii. centers update their dual variable *u_k_ ←u_k_* + *β_k_* -*z*

For logistic regression, the center *β*-update requires inner Newton iterations, whereas for linear regression it has a closed-form solution. Age and sex were standardized before fitting, to improve convergence, and the estimates were converted back to the original scale. The required means and SDs took one extra federated round. The penalty *ρ* started at 2 and, by residual balancing, was doubled or halved every five iterations when one residual exceeded ten times the other, up to 1,000.^5^ Iteration stopped when both the primal and dual residuals were below 10 ⁻⁶, with at most 5,000 iterations. ADMM converges for convex problems such as GLMs but can be slow, depending on *ρ*.^5^ Standard errors were computed from the summed information matrix at the final estimate.

#### M5: Surrogate Likelihood (logistic and linear)

Following Jordan et al.^4^, one surrogate center (here center 1, the largest) first fits a local MLE *β*\* using its own data. All centers *k* = 1 *,…, K* then send the gradient of their local log-likelihood ∇ *l_k_* ( *β*\* ) to the coordinator, which forms the correction term

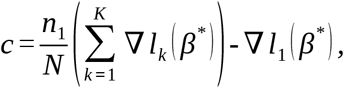

where *l_k_* is the summed log-likelihood at center *k*, and *n*_1_ and *N* are the numbers of patients at the surrogate center and overall. The surrogate center then maximizes *l*_1_ ( *β* ) + *c*^⊤^ *β* with Newton’s method. We repeated this for 10 rounds, updating *β*\* each round, and computed standard errors from the summed information matrix. To assess dependence on the surrogate center, we repeated the analysis with each center as surrogate center (**eTable 2**).

#### M6: Exact Sufficient Statistics (linear only)

Each center *k* = 1 *,…, K* sends the sufficient statistics 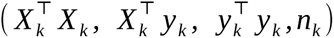 where *X_k_* is its design matrix, *y_k_* its outcome vector, and *n_k_* its sample size. The coordinator solves the summed normal equations

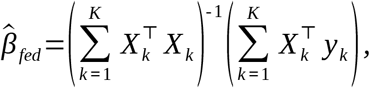

which yields the same estimate as the centralized analysis, in one round. The residual variance, needed for the standard errors, is

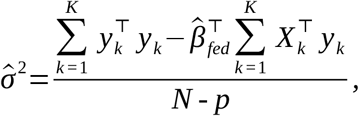

where 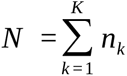 and *p* is the number of coefficients. M6 applies only to linear regression, because, with continuous covariates, only for the Gaussian linear model do summaries shared once determine the estimate.

### Federated Basic Descriptive Statistics and Intergroup Testing

Descriptive statistics and group comparisons were also federated. For continuous variables (age, BMI and NRS arm pain), each center provided its sample size *n* ₖ, the sum of its values *Σ x ᵢ* ₖ and the sum of their squares *Σ x ᵢ* ₖ^2^. From these, the coordinator calculated the overall means and variance, *s*^2^ = ( *Σ x*^2^ -( *Σ x* )^2^ / *N* ) / ( *N* - 1 ). For comparisons between two groups (e.g., age by diagnosis), each center sent group sizes, means and variances, which the coordinator combined across centers before computing the Welch t statistic and Welch-Satterthwaite degrees of freedom. For categorical variables (e.g., sex by diagnosis), each center sent its 2 *×* 2 cell counts, which the coordinator summed to compute the Pearson chi-square statistic with Yates’ continuity correction.

Each analysis required one communication round,^7^ and summing the summaries reproduced the centralized result.

### Equivalence Assessment

We assessed the agreement between the federated and centralized analyses by the largest absolute difference between corresponding regression coefficients: *Δ_max_* =*max*∣*β̂ _j, fed_* − *β̂ _j, central_*∣, where j indexes the intercept, age and sex. We considered a federated method to agree with the centralized analysis to *machine precision* if *Δ_max_* was below 10^-12^, meaning that remaining differences reflect only computer rounding error. Differences above this level but below 0.01 were practically classified as *negligible*.

### Federated Model Assumption Checks

To check model assumptions, we ran federated diagnostics for the methods that reproduced the centralized estimates (M3/M3b and M6). From binned counts and sums returned by each center, we assessed the distribution of outcomes and residuals, residuals by fitted value and age group, calibration (Hosmer-Lemeshow test), influential observations (Cook’s distance) and collinearity, overall and per center (**eMethods**, **eTables 3** and **4**, **eFigure 2**).

## Results

### Study Population

Of the 8,931 eligible patients, 4,021 (45.0%) were excluded for missing preoperative or 12-month NRS arm pain, 374 for a preoperative score of 0, and 41 because their center had fewer than 20 complete cases (**eFigure 1** and **eTable 1**). The final cohort comprised 4,495 patients from 23 centers with 20 to 765 patients each (**eTable 5**): 2,091 (46.5%) female, 4,016 (89.3%) radiculopathy, 479 (10.7%) myelopathy.

### Federated Summary Statistics and Intergroup Testing

Patients with myelopathy were older than those with radiculopathy (mean 56.9 vs 50.9 years, *P* < .001). Sex was not associated with diagnosis ( *P* = .975). All federated basic statistics matched the centralized results to machine precision in one round (largest difference 1.14 *×* 10^-13^, **Table 1**).

**Table 1.** Descriptive Statistics and Group Comparisons Computed on the Pooled Patient Data (Centralized) and From Center-Level Counts and Sums in 1 Communication Round (Federated), N = 4,495.

| **Statistic** | **Centralized analysis** | **Federated analysis** | **Absolute difference, \|Δ\|<sup>a</sup>** |
|---|---|---|---|
| **Age, years** |  |  |  |
| Mean | 51.5 | 51.5 | 0 |
| SD | 9.72 | 9.72 | 1.07 × 10<sup>−14</sup> |
| **BMI, kg/m<sup>2</sup>** |  |  |  |
| Mean | 27.1 | 27.1 | 7.11 × 10<sup>−15</sup> |
| **NRS arm pain at baseline** |  |  |  |
| Mean | 6.08 | 6.08 | 0 |
| SD | 2.30 | 2.30 | 2.66 × 10<sup>−15</sup> |
| **NRS arm pain at 12 months** |  |  |  |
| Mean | 2.86 | 2.86 | 0 |
| SD | 2.94 | 2.94 | 8.88 × 10<sup>−16</sup> |
| **Mean age by diagnosis, years** |  |  |  |
| Radiculopathy | 50.9 | 50.9 | 0 |
| Myelopathy | 56.9 | 56.9 | 0 |
| **Welch *t* test, age by diagnosis<sup>b</sup>** |  |  |  |
| *t* | −10.67 | −10.67 | 3.55 × 10<sup>−15</sup> |
| df | 548.8 | 548.8 | 1.14 × 10<sup>−13</sup> |
| *P* value | <.001 | <.001 | 1.06 × 10<sup>−37</sup> |
| **Pearson χ<sup>2</sup> test, sex by diagnosis<sup>c</sup>** |  |  |  |
| χ<sup>2</sup> | 0.001 | 0.001 | 0 |
| df | 1 | 1 | 0 |
| *P* value | .975 | .975 | 0 |

BMI, body mass index; df, degrees of freedom; NRS, numeric rating scale; SD, standard deviation.
<sup>a</sup> Values below 10<sup>−12</sup> reflect computer rounding error only.
<sup>b</sup> Federated: each center sent the number of patients, sum and sum of squares of age per diagnosis, which the coordinator summed to compute the group means, variances, *t* and Welch-Satterthwaite df. Centralized: Welch *t* test on the pooled data.
<sup>c</sup> With Yates continuity correction. Federated: each center sent its 2 × 2 table of sex by diagnosis, which the coordinator summed before testing. Centralized: the same test on the pooled data.

### Federated Logistic Regression

Iterative distributed Newton (M3 and M3b) reproduced the centralized logistic model to machine precision in four iterations (Δmax = 3.55 × 10⁻¹⁵, **Table 2**). For M3, the largest coefficient change fell from 1.22 to 0.0545, 1.71 × 10⁻⁴ and 1.41 × 10⁻⁹ (**Figure 1A**).

**Figure 1.**
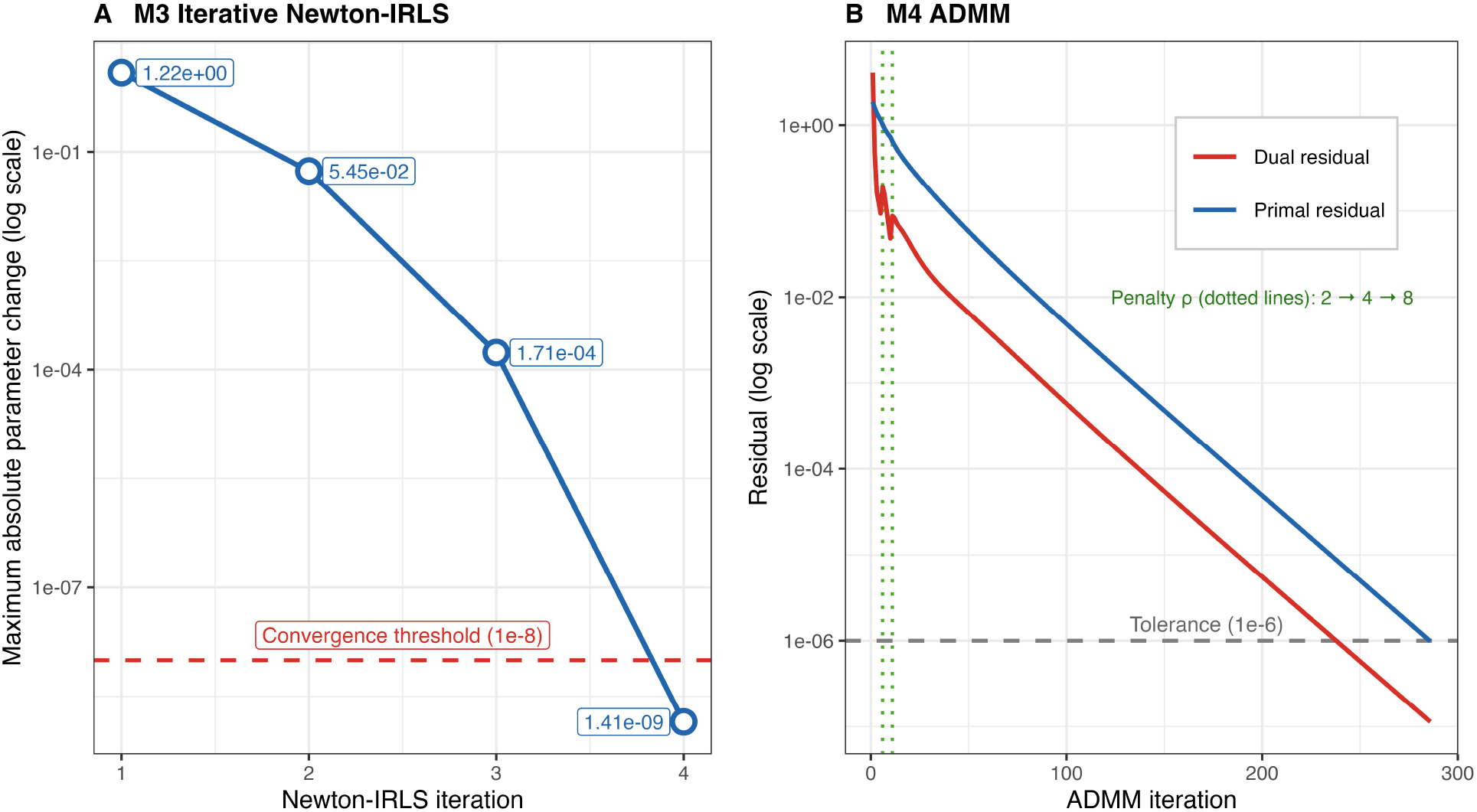
Convergence trajectories of iterative federated methods. (A) M3 (IRLS), logistic regression: largest change in any coefficient per iteration. The change fell below the convergence threshold of 10⁻⁸ after 4 iterations. (B) M4 (ADMM), logistic regression: primal (blue) and dual (red) residuals per iteration. Both fell below the tolerance of 10^-6^ after 286 iterations. Dotted green lines mark where the penalty ρ was adjusted (from 2 to 4, then to 8). ADMM, alternating direction method of multipliers; IRLS, iteratively reweighted least squares.

**Table 2.** Logistic Regression of MCID Achievement and Linear Regression of 12-Month Arm Pain on Age and Sex, Fitted Centrally and With Each Federated Method.

| **Method** | **Intercept, β (SE)** | **Age, per year, β (SE)** | **Male sex, β (SE)** | **Δ<sub>max</sub>** | **Round<sup>a</sup>** |
|---|---|---|---|---|---|
| **Logistic regression, MCID achievement (log-odds scale)** |  |  |  |  |  |
| Centralized analysis | 1.2730 (0.1741) | −0.01469 (0.00318) | −0.0885 (0.0619) | — | — |
| M1, meta-analysis | 1.2245 (0.1795) | −0.01448 (0.00329) | −0.0868 (0.0634) | 0.04853 | 1 |
| M2, one-shot Newton | 1.2184 (0.1677) | −0.01389 (0.00308) | −0.0832 (0.0601) | 0.05468 | 1 |
| M3, iterative Newton | 1.2730 (0.1741) | −0.01469 (0.00318) | −0.0885 (0.0619) | 3.55 × 10<sup>−15</sup> | 4 |
| M3b, exact Newton<sup>b</sup> | 1.2730 (0.2193) | −0.01469 (0.00410) | −0.0885 (0.0848) | 3.55 × 10<sup>−15</sup> | 4 |
| M4, ADMM | 1.2730 (0.1741) | −0.01469 (0.00318) | −0.0885 (0.0619) | 7.79 × 10<sup>−8</sup> | 286 |
| M5, surrogate likelihood<sup>c</sup> | 1.2730 (0.1741) | −0.01469 (0.00318) | −0.0885 (0.0619) | 5.14 × 10<sup>−11</sup> | 10 |
| **Linear regression, 12-month NRS arm pain (NRS points)** |  |  |  |  |  |
| Centralized analysis | 1.7653 (0.2457) | 0.01751 (0.00452) | 0.3642 (0.0880) | — | — |
| M1, meta-analysis | 1.8330 (0.2462) | 0.01651 (0.00453) | 0.3398 (0.0877) | 0.06768 | 1 |
| M4, ADMM | 1.7653 (0.2457) | 0.01751 (0.00452) | 0.3642 (0.0880) | 7.33 × 10<sup>−8</sup> | 606 |
| M5, surrogate likelihood<sup>c</sup> | 1.7653 (0.2457) | 0.01751 (0.00452) | 0.3642 (0.0880) | 7.05 × 10<sup>−12</sup> | 10 |
| M6, sufficient statistics | 1.7653 (0.2457) | 0.01751 (0.00452) | 0.3642 (0.0880) | 5.77 × 10<sup>−15</sup> | 1 |

ADMM, alternating direction method of multipliers; MCID, minimum clinically important difference (arm pain at 12 months at least 50% lower than at baseline<sup>18</sup>); NRS, numeric rating scale; SE, standard error; β, regression coefficient; Δ<sub>max</sub>, largest absolute difference from the centralized coefficients.
<sup>a</sup> Communication rounds (algorithm iterations), excluding 1 exchange for standard errors (M3 to M5) and 1 for standardizing age and sex (M4).
<sup>b</sup> With cluster-robust standard errors.
<sup>c</sup> With the largest center (center 1) as surrogate center (**eTable 2** shows all centers).

M2 (one-shot Newton) and M1 (meta-analysis) deviated mainly in the intercept (1.2184 and 1.2245 vs 1.2730, Δ = 0.0547 and 0.0485), while the age and sex coefficients differed by less than 0.01. With age and sex standardized, M4 (ADMM) reached the centralized estimate after 286 iterations ( *Δmax* = 7.79 × 10⁻⁸, **Figure 1B**).

M5 (surrogate likelihood) with the largest center as surrogate center reached *Δmax* = 5.14 × 10⁻¹¹ after 10 rounds (**Table 2**), however the result depended strongly on the choice of surrogate center (**eTable 2**). After one round, Δmax ranged from 0.007 to 4.83 across 23 centers, and five small centers remained far off after 10 rounds ( *Δ max* 0.020 to 1.41).

### Federated Linear Regression

M6 (exact sufficient statistics) reproduced the centralized linear model to machine precision in one round (Δmax = 5.77 × 10⁻¹⁵, **Table 2**). M1 showed its main deviation in the intercept (1.8330 vs 1.7653, Δ = 0.0677), with smaller differences in age (0.01651 vs 0.01751) and sex (0.3398 vs 0.3642). M4 converged to the centralized estimates after 606 iterations (Δmax = 7.33 × 10⁻⁸), and M5 reached the centralized estimate using the largest center as surrogate center (Δmax = 7.05 × 10⁻¹²) but again, depended on the choice of surrogate center (**eTable 2**).

### Method Comparison Summary

**Figure 2** compares the regression estimates, and **Table 3** summarizes the methods. M3/M3b and M6 reproduced the centralized MLE to machine precision in four and one iterations, respectively. M4 achieved similar estimates but required substantially more iterations. M5 performance remained highly sensitive to the choice of surrogate center, whereas M1 and M2 produced approximate estimates with slightly larger deviations.

**Figure 2.**
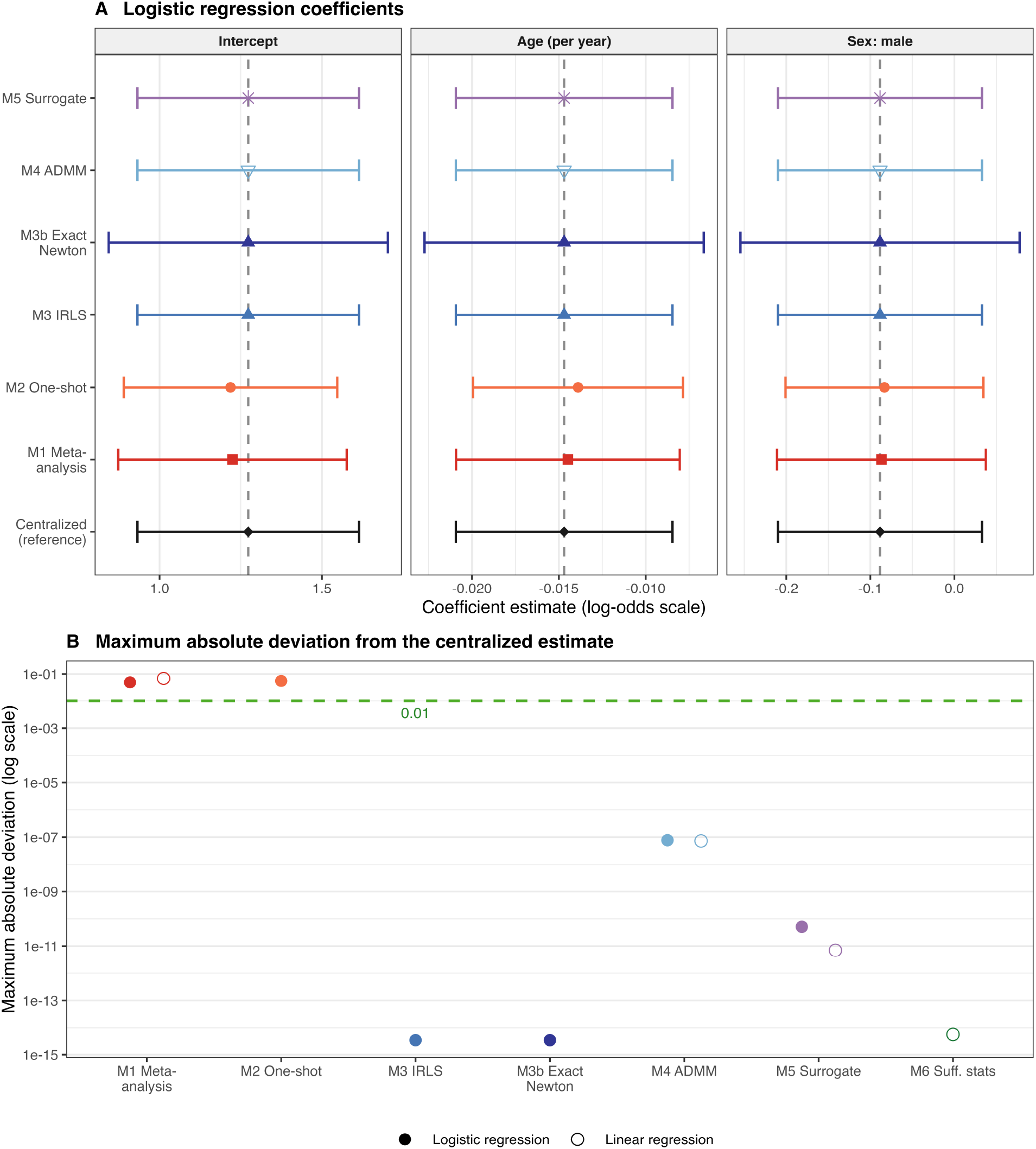
Comparison of centralized and federated coefficient estimates. (A) Logistic regression coefficients for MCID achievement (12-month NRS arm pain). Point estimates and 95% confidence intervals are shown for the intercept, age, and sex (male) across all methods. The dashed vertical line indicates the centralized estimate. Each federated method combines information across centers differently: M1 (meta-analysis) averages center-specific estimates, M2 (one-shot) performs a single Newton update from a common starting point, M3 (IRLS) and M3b (exact distributed Newton) iteratively reconstruct the summed likelihood, M4 (ADMM) enforces agreement between centers via a consensus optimization scheme, and M5 (surrogate likelihood) approximates the summed likelihood using a single surrogate center. Methods M3, M3b, M4 and M5 match the centralized solution. M3b shows wider, cluster-robust confidence intervals. M1 and M2 deviate slightly. (B) Maximum absolute deviation from the centralized coefficients ( Δ max ) on a logarithmic scale. Each point represents the largest coefficient difference for a given method. Filled points show logistic regression and open points linear regression. Methods M3, M3b, and M6 (sufficient statistics) achieve machine-precision agreement with the centralized solution (differences ¿ 10^-12^). M4 and M5 also come very close ( Δ max ¿ 10^-7^). M1 and M2 deviate more. The dashed horizontal line ( Δ max = 0.01) provides a reference threshold for practically meaningful deviation. ADMM, alternating direction method of multipliers; IRLS, iteratively reweighted least squares; MCID, minimum clinically important difference; NRS, numeric rating scale.

**Table 3.** Communication Rounds and Agreement With the Centralized Coefficients for Each Federated Method in Logistic and Linear Regression.

| **Method** | **Rounds<sup>a</sup>** | **Δ<sub>max</sub>, logistic** | **Δ<sub>max</sub>, linear** | **Agreement<sup>b</sup>** | **Comment** |
|---|---|---|---|---|---|
| M1, meta-analysis | 1 | 0.04853 | 0.06768 | Approximate | Deviates when centers differ |
| M2, one-shot Newton | 1 | 0.05468 | — | Approximate | Error mainly in the intercept |
| M3, iterative Newton | 4 | 3.55 × 10<sup>−15</sup> | — | Machine precision | Suitable for logistic regression |
| M3b, exact Newton | 4 | 3.55 × 10<sup>−15</sup> | — | Machine precision | As M3, with cluster-robust standard errors |
| M4, ADMM | 286 / 606<sup>c</sup> | 7.79 × 10<sup>−8</sup> | 7.33 × 10<sup>−8</sup> | Negligible | Needs standardized covariates |
| M5, surrogate likelihood | 10 | 5.14 × 10<sup>−11</sup> | 7.05 × 10<sup>−12</sup> | Negligible<sup>d</sup> | Depends on surrogate center |
| M6, sufficient statistics | 1 | — | 5.77 × 10<sup>−15</sup> | Machine precision | Suitable for linear regression |

ADMM, alternating direction method of multipliers; Δ<sub>max</sub>, largest absolute difference from the centralized coefficients.
<sup>a</sup> Communication rounds (algorithm iterations), excluding 1 exchange for standard errors (M3 to M5) and 1 for standardizing age and sex (M4).
<sup>b</sup> Machine precision, Δ<sub>max</sub> below 10<sup>−12</sup>. Negligible, 10<sup>−12</sup> to below 0.01. Approximate, 0.01 or more.
<sup>c</sup> Logistic / linear regression.
<sup>d</sup> With center 1 as surrogate center. Up to 1.41 (logistic) and 5.15 (linear) with other centers (**eTable 2**).

## Discussion

In this simulation study using real registry data, iterative distributed Newton (four rounds, logistic regression) and exact sufficient statistics (one round, linear regression) reproduced the centralized analysis to machine precision. ADMM reached the centralized estimates but required hundreds of iterations, while meta-analysis and one-shot Newton deviated slightly. Surrogate likelihood showed substantial variation depending on the selected surrogate center. Furthermore, we show that we can check for model assumptions reliably, without the need to share individual patient-level data.

These findings support the feasibility of reproducing centralized analysis without exchanging patient-level data between centers. This is especially relevant for multicenter research, where sharing data is restricted by legal or institutional rules.^1,2,24,25^ Our study shows that federated and centralized estimates agree to machine precision. Federated statistics may facilitate multicenter studies by allowing centers to retain their data locally and only share summary-level data, which is in line with the GDPR principle of data minimization.^1^ However, these summaries are not necessarily anonymous, as gradients from small centers may still reveal individual patient information,^6,19^ which differential privacy^26^ or secure aggregation^27^ can mitigate.

Our findings are consistent with previous work demonstrating that Newton methods can reproduce centralized logistic regression estimates, as shown in GLORE framework^6^ and DataSHIELD.^7^ Although surrogate likelihood methods have approached the centralized estimate in earlier studies,^3,4^ our results demonstrate that the method, in a large heterogeneous registry, is highly sensitive on the choice of surrogate center. Similarly, ADMM needed hundreds of iterations, consistent with its known slow convergence to high accuracy.^5^ This is impractical when communicating between multiple real-world computational nodes. Meta-analysis, which combines separately estimated center-level coefficients instead of aggregate information, differs from the centralized estimate when centers are heterogeneous.^22^

These findings suggest that exact sufficient statistics appear suitable for federated linear regression, and iterative distributed Newton for federated logistic regression in data like ours. The latter can also provide cluster-robust standard errors for patients clustered within centers.^23^ One-shot Newton may suffice for exploratory analyses of associations, when approximations are sufficient. We do not recommend surrogate likelihood unless the choice of surrogate center is justified and its effect analyzed.

When employing GLMs, it is crucial to check the models’ assumptions. Within federated statistics, this aspect has previously been underappreciated.^14^ In our simulation study, we show that we can calculate precise estimates of key assumption checks without sharing individual patient-level data, for both the Newton and sufficient statistics methods. This represents an important step towards the wider adoption of federated statistics in multicenter research.

## Limitations

First, this was a simulated federated analysis of real registry data. The findings are methodological and may not generalize to other data, models or implementations. All analyses were performed in a single computing environment, which does not account for real networks with latency, center dropout or system heterogeneity.^11^ Second, the models included only two covariates for the sake of the simulation study, and complete case analysis excluded almost half of the eligible patients due to missing NRS data (**eFigure 1** and **eTable 1**). Furthermore, with 23 centers, CR1 standard errors may be slightly too small.^23^ Finally, all methods assumed the same predictor effects at every center. Federated mixed-effects GLMs, which allow center-specific effects, have been developed^28^ and are a natural next step.

### Conclusions

In this simulation study using real data from 23 SweSpine centers, exact sufficient statistics for linear regression and iterative distributed Newton for logistic regression reproduced the centralized estimates to machine precision in one and four communication rounds, respectively. Furthermore, model diagnostics could also be computed federally and matched those of the centralized analysis. These findings support the robust feasibility of federated regression for multicenter and multinational studies without sharing individual patient-level data and provide guidance on which federated regression methods are most suitable in this context.

## Data Availability

The SweSpine data analyzed in this study are not publicly available because they are individual patient-level health data governed by Swedish law and the General Data Protection Regulation. Data may be requested from the SweSpine registry, subject to ethical approval and a data transfer agreement.

## List of abbreviations

ACDF: Anterior cervical discectomy and fusion;
IPLD: individual patient-level data;
ADMM: Alternating direction method of multipliers;
BMI: Body mass index;
CI: Confidence interval;
CR1: Cluster-robust variance estimator, type 1;
EQ-5D: EuroQol 5-dimension questionnaire;
GDPR: General Data Protection Regulation;
GLMs: Generalized linear models;
IRLS: Iteratively reweighted least squares;
MCID: Minimum clinically important difference;
MLE: Maximum likelihood estimate;
NDI: Neck Disability Index;
NRS: Numeric rating scale;
OLS: Ordinary least squares;
SD: Standard deviation;
SE: Standard error;
SweSpine: The Swedish Spine Registry

## Declarations

### Ethics approval and consent to participate

This study was approved by the Swedish Ethical Review Authority, approval number (Dnr: 2020-00193, 2021-04773, 2025-08719-02). All patients registered in SweSpine provide informed consent for the use of their prospectively collected data for research purposes at the time of registration.

### Consent for publication

No individual person’s data, images or identifiable details are presented in this manuscript.

### Availability of data and materials

The SweSpine data analyzed during the current study are not publicly available because they are individual patient-level health data governed by Swedish law and the General Data Protection Regulation, and were used with permission from the SweSpine registry for the current study. Data may be requested from the Swedish Society of Spinal Surgeons and SweSpine registry subject to ethical approval and a data transfer agreement.

## Authors’ contributions

BB, VES and AET designed the study. BB implemented the federated algorithms and performed the statistical analysis. ZN curated and prepared the registry dataset. VES and VGE further contributed to outcome analysis and clinical interpretation. CM provided statistical methodological input. ZN, AHS, RR, CW, DW, MMR, ND, NK, JHu, TM, PG, AAD, DK, TO, MØA, JHa, BK and AM contributed to interpretation of the results and revision of the manuscript. BB drafted the manuscript. VES, AET, EE supervised the study. All authors read and approved the final manuscript.

## Acknowledgements

We thank the Swedish Society of Spinal Surgeons and all contributing SweSpine centers for maintaining the registry, and the patients who consented to the use of their data.

## Supplements

eMethods. Federated Model Diagnostics

**eFigure 1.**
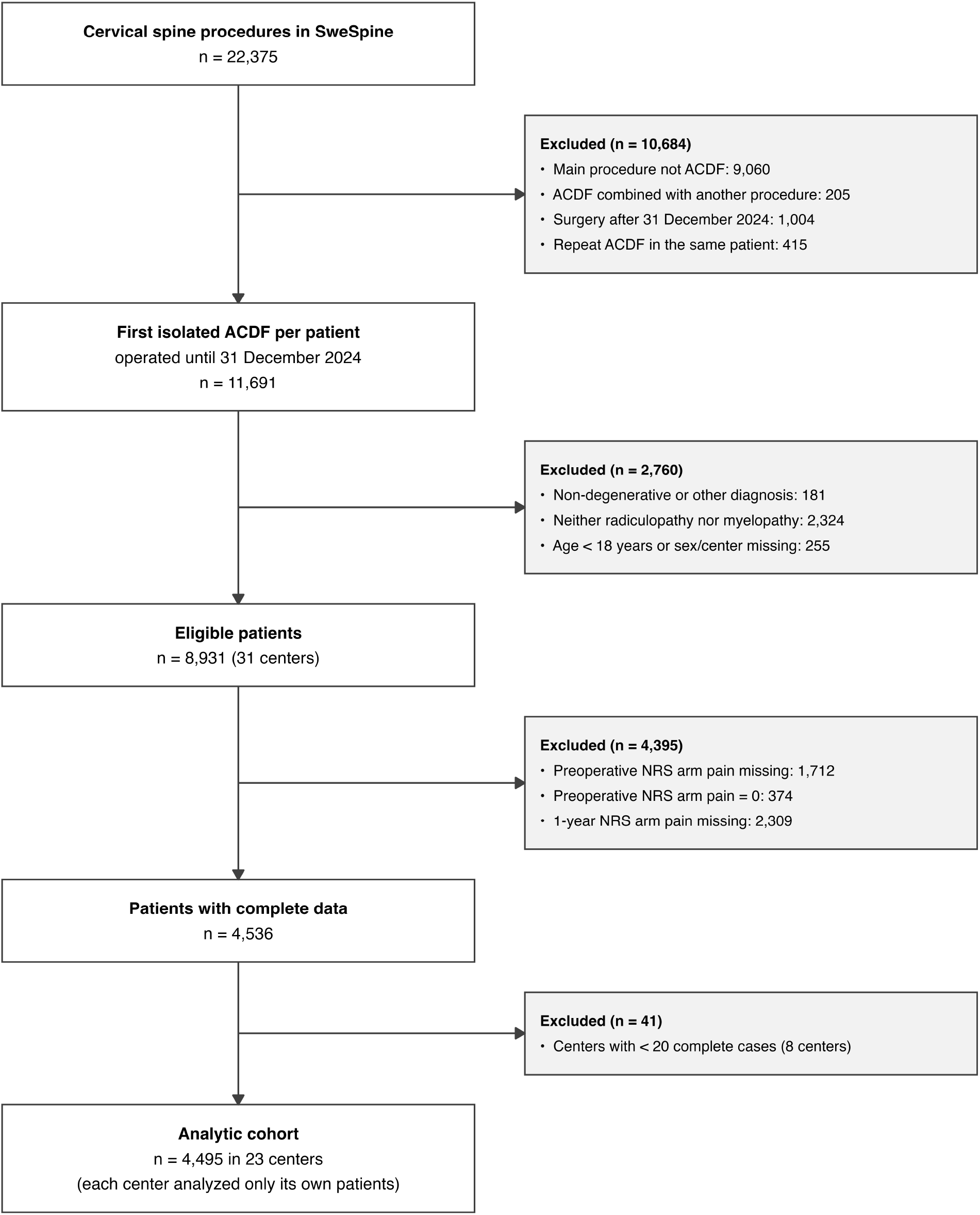
Patient Flow From the Swedish Spine Registry Extract to the Analytic Cohort. Selection of patients from the SweSpine extract to the analytic cohort. ACDF, anterior cervical discectomy and fusion. NRS, numeric rating scale.

**eFigure 2.**
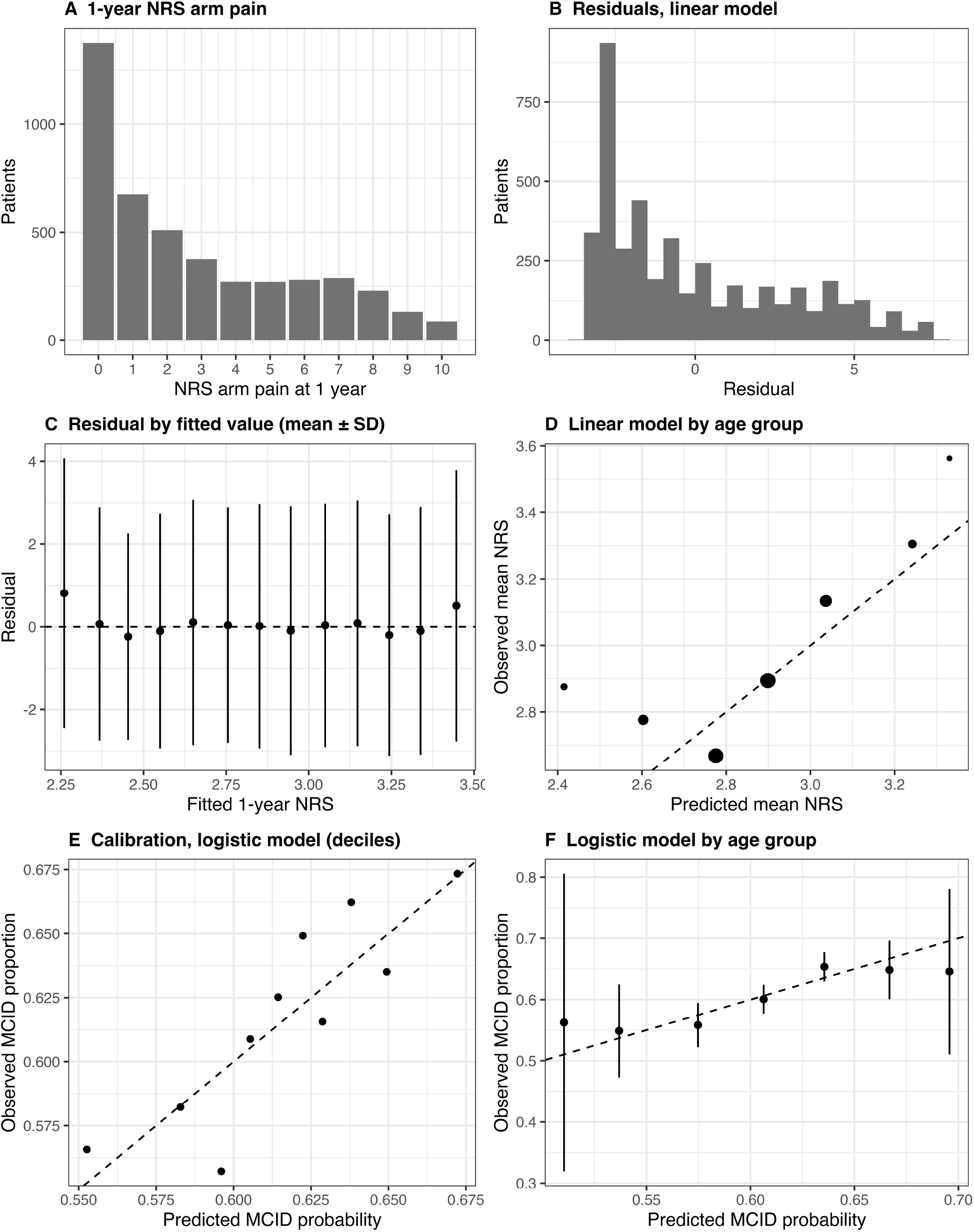
Federated Model Diagnostics, Drawn From Counts and Sums Returned by Each Center. All panels were drawn from counts and sums returned by each center. No individual patient data were pooled. (A) Distribution of 1-year NRS arm pain. (B) Residuals of the linear model (M6). (C) Mean residual (± SD) of the linear model by fitted value, in bins of 0.1 NRS points. (D) Observed vs predicted mean NRS by 10-year age group. Larger points stand for more patients. (E) Calibration of the logistic model (M3/M3b): observed vs predicted MCID proportion in deciles of predicted probability. (F) Observed vs predicted MCID proportion by 10-year age group, with 95% confidence intervals. Dashed lines show perfect agreement (D to F) or a residual of zero (C). Groups with fewer than 10 patients are not shown. *CI, confidence interval. MCID indicates minimum clinically important difference. NRS, numeric rating scale. SD, standard deviation*.

**eTable 1.**
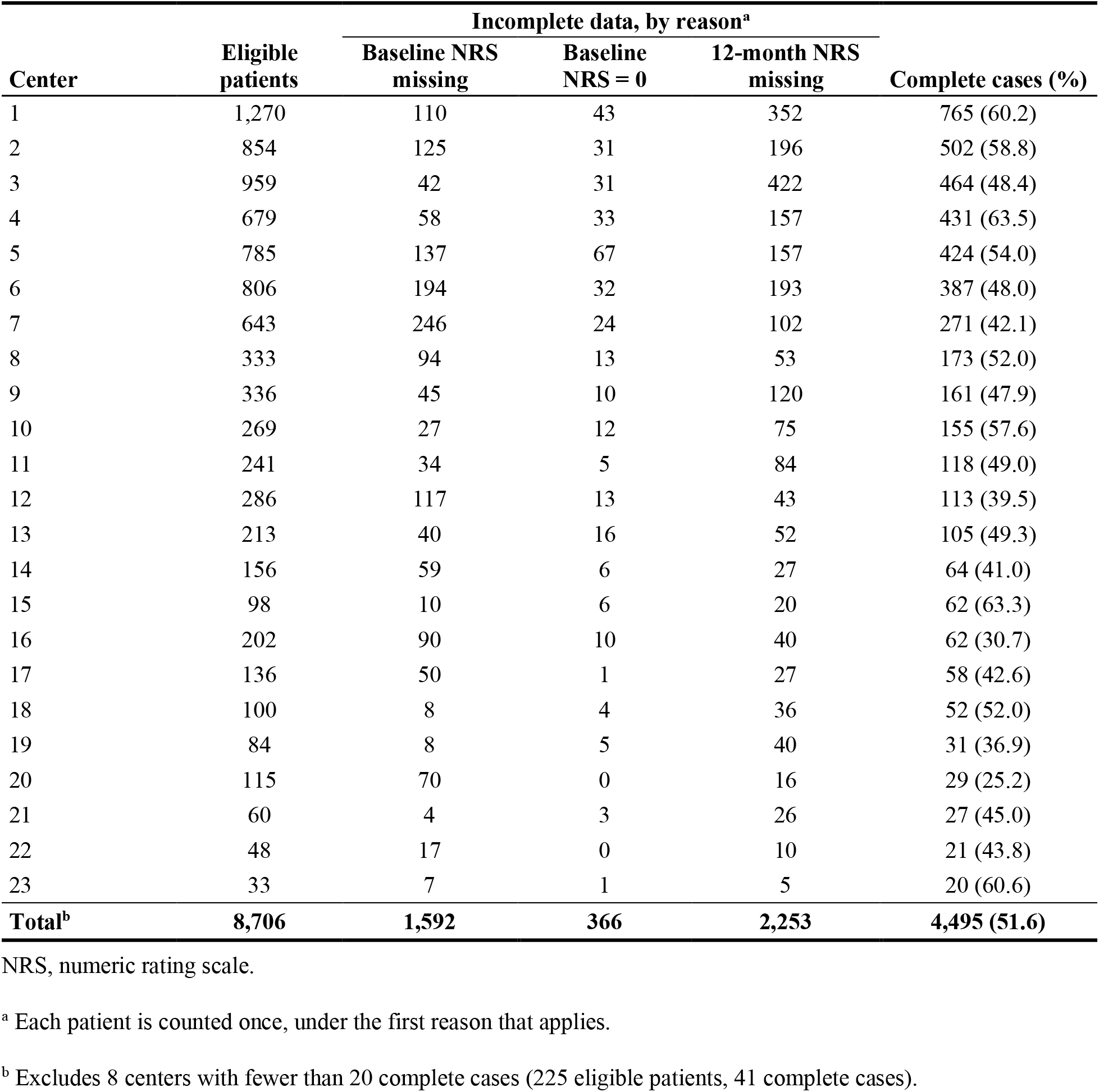
Patients Meeting All Inclusion Criteria Except Complete Arm Pain Data, Reasons for Incomplete Data and Complete Cases in Each of the 23 Included Centers.

**eTable 2.**
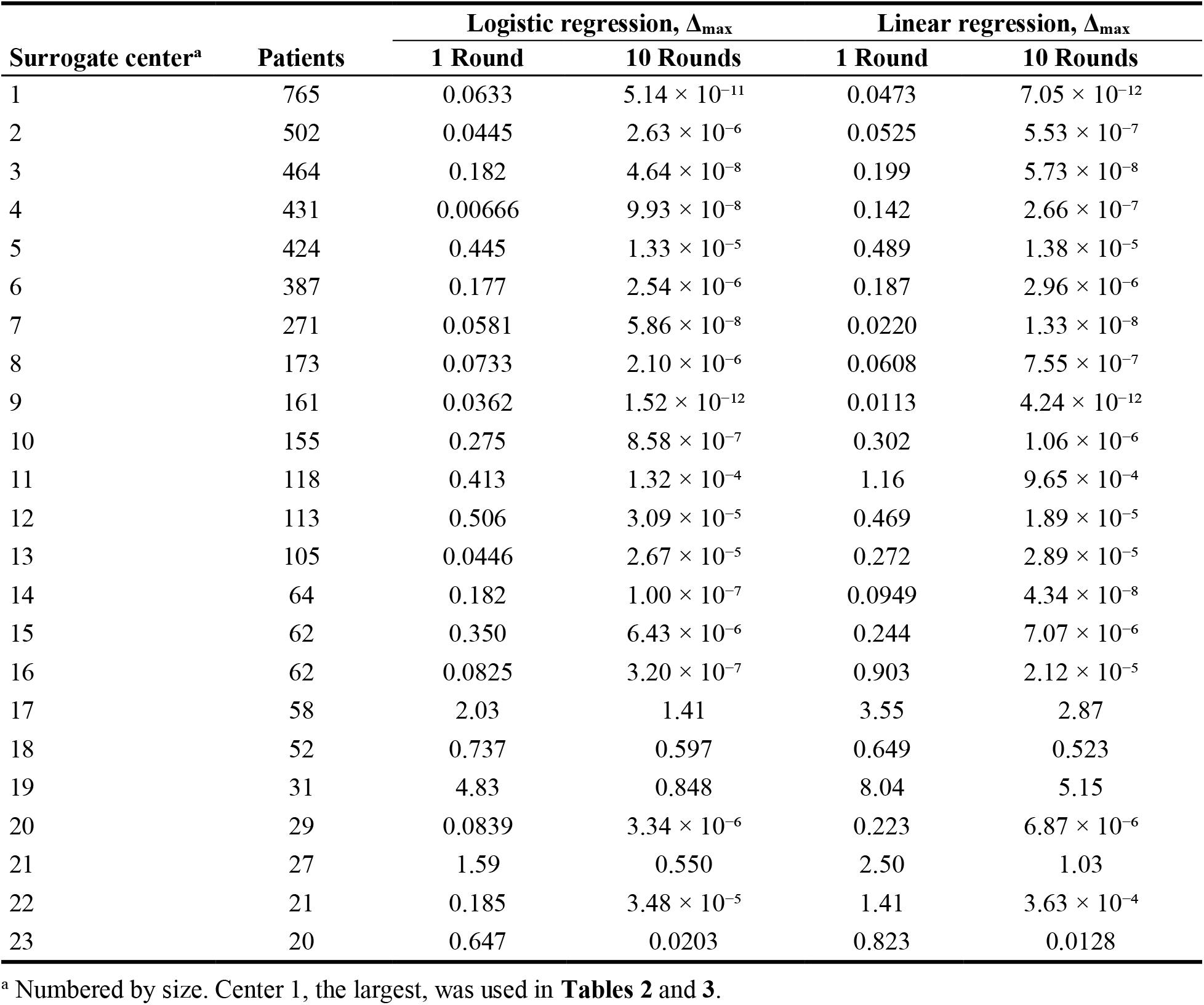
Largest Absolute Difference From the Centralized Coefficients (Δ_max_) After 1 and 10 Rounds of Surrogate Likelihood (M5), With Each Center in Turn as Surrogate Center.

|  |  | **Logistic regression, Δ<sub>max</sub>** |  | **Linear regression, Δ<sub>max</sub>** |  |
| **Surrogate center<sup>a</sup>** | **Patients** | **1 Round** | **10 Rounds** | **1 Round** | **10 Rounds** |
|---|---|---|---|---|---|
| 1 | 765 | 0.0633 | 5.14 × 10<sup>−11</sup> | 0.0473 | 7.05 × 10<sup>−12</sup> |
| 2 | 502 | 0.0445 | 2.63 × 10<sup>−6</sup> | 0.0525 | 5.53 × 10<sup>−7</sup> |
| 3 | 464 | 0.182 | 4.64 × 10<sup>−8</sup> | 0.199 | 5.73 × 10<sup>−8</sup> |
| 4 | 431 | 0.00666 | 9.93 × 10<sup>−8</sup> | 0.142 | 2.66 × 10<sup>−7</sup> |
| 5 | 424 | 0.445 | 1.33 × 10<sup>−5</sup> | 0.489 | 1.38 × 10<sup>−5</sup> |
| 6 | 387 | 0.177 | 2.54 × 10<sup>−6</sup> | 0.187 | 2.96 × 10<sup>−6</sup> |
| 7 | 271 | 0.0581 | 5.86 × 10<sup>−8</sup> | 0.0220 | 1.33 × 10<sup>−8</sup> |
| 8 | 173 | 0.0733 | 2.10 × 10<sup>−6</sup> | 0.0608 | 7.55 × 10<sup>−7</sup> |
| 9 | 161 | 0.0362 | 1.52 × 10<sup>−12</sup> | 0.0113 | 4.24 × 10<sup>−12</sup> |
| 10 | 155 | 0.275 | 8.58 × 10<sup>−7</sup> | 0.302 | 1.06 × 10<sup>−6</sup> |
| 11 | 118 | 0.413 | 1.32 × 10<sup>−4</sup> | 1.16 | 9.65 × 10<sup>−4</sup> |
| 12 | 113 | 0.506 | 3.09 × 10<sup>−5</sup> | 0.469 | 1.89 × 10<sup>−5</sup> |
| 13 | 105 | 0.0446 | 2.67 × 10<sup>−5</sup> | 0.272 | 2.89 × 10<sup>−5</sup> |
| 14 | 64 | 0.182 | 1.00 × 10<sup>−7</sup> | 0.0949 | 4.34 × 10<sup>−8</sup> |
| 15 | 62 | 0.350 | 6.43 × 10<sup>−6</sup> | 0.244 | 7.07 × 10<sup>−6</sup> |
| 16 | 62 | 0.0825 | 3.20 × 10<sup>−7</sup> | 0.903 | 2.12 × 10<sup>−5</sup> |
| 17 | 58 | 2.03 | 1.41 | 3.55 | 2.87 |
| 18 | 52 | 0.737 | 0.597 | 0.649 | 0.523 |
| 19 | 31 | 4.83 | 0.848 | 8.04 | 5.15 |
| 20 | 29 | 0.0839 | 3.34 × 10<sup>−6</sup> | 0.223 | 6.87 × 10<sup>−6</sup> |
| 21 | 27 | 1.59 | 0.550 | 2.50 | 1.03 |
| 22 | 21 | 0.185 | 3.48 × 10<sup>−5</sup> | 1.41 | 3.63 × 10<sup>−4</sup> |
| 23 | 20 | 0.647 | 0.0203 | 0.823 | 0.0128 |

<sup>a</sup> Numbered by size. Center 1, the largest, was used in **Tables 2** and **3**.

**eTable 3.** Diagnostics of the Linear (M6) and Logistic (M3 and M3b) Models, Computed From Center-Level Counts and Sums and Identical to the Centralized Diagnostics.

| **Diagnostic** | **Value** |
|---|---|
| **Predictors, both models** |  |
| Correlation of age and sex | −0.094 |
| Variance inflation factor | 1.009 |
| **Linear regression, 12-month NRS arm pain (M6)** |  |
| Patients with NRS = 0 at 12 months, % | 30.6 |
| Residual SD | 2.93 |
| Residual skewness | 0.78 |
| Residual excess kurtosis | −0.61 |
| Cook distance above 4/N, number (largest value) | 185 (0.0044) |
| **Logistic regression, MCID achievement (M3 and M3b)** |  |
| Hosmer-Lemeshow test<sup>a</sup> | χ<sup>2</sup> = 6.81, df = 8, *P* = .56 |
| Observed MCID proportion across deciles | 0.557 to 0.673 |
| Predicted MCID proportion across deciles | 0.553 to 0.672 |
| Cook distance above 4/N, number (largest value) | 33 (0.0017) |

df, degrees of freedom; MCID, minimum clinically important difference (arm pain at 12 months at least 50% lower than at baseline)<sup>1</sup>; N, total number of patients (4,495); NRS, numeric rating scale; SD, standard deviation.
<sup>a</sup> Ten groups, by deciles of predicted probability.

**eTable 4.** Diagnostics of the Linear (M6) and Logistic (M3 and M3b) Models in Each Center, Computed From Center-Level Counts and Sums.

|  |  | **Linear regression, 12-month NRS arm pain (M6)** |  |  |  | **Logistic regression, MCID achievement (M3 and M3b)** |  |  |
| **Center** | **Patients** | **NRS = 0, %** | **Residual, mean (SD)** | **Residual skewness** | **Cook distance > 4/N** | **MCID, observed / expected<sup>a</sup>** | **Observed / expected ratio** | **Cook distance > 4/N** |
|---|---|---|---|---|---|---|---|---|
| 1 | 765 | 34.8 | −0.39 (2.83) | 1.05 | 30 | 517 / 470.4 | 1.10 | 8 |
| 2 | 502 | 31.5 | −0.06 (2.89) | 0.85 | 20 | 319 / 312.2 | 1.02 | 6 |
| 3 | 464 | 36.6 | −0.36 (2.90) | 1.05 | 17 | 318 / 284.0 | 1.12 | 4 |
| 4 | 431 | 25.3 | 0.52 (3.05) | 0.46 | 17 | 231 / 266.1 | 0.87 | 2 |
| 5 | 424 | 25.0 | 0.41 (3.02) | 0.55 | 26 | 218 / 257.5 | 0.85 | 4 |
| 6 | 387 | 27.6 | −0.04 (2.85) | 0.87 | 10 | 244 / 236.8 | 1.03 | 1 |
| 7 | 271 | 29.9 | 0.09 (2.91) | 0.63 | 7 | 172 / 166.7 | 1.03 | 2 |
| 8 | 173 | 31.8 | −0.29 (2.69) | 0.84 | 9 | 110 / 105.3 | 1.04 | 0 |
| 9 | 161 | 31.1 | 0.10 (2.92) | 0.60 | 5 | 91 / 98.8 | 0.92 | 2 |
| 10 | 155 | 21.3 | 0.44 (2.94) | 0.58 | 10 | 81 / 94.4 | 0.86 | 3 |
| 11 | 118 | 31.4 | 0.10 (3.04) | 0.67 | 6 | 70 / 71.4 | 0.98 | 0 |
| 12 | 113 | 23.9 | 0.36 (2.82) | 0.61 | 7 | 63 / 70.3 | 0.90 | 0 |
| 13 | 105 | 28.6 | 0.51 (3.03) | 0.49 | 5 | 59 / 65.2 | 0.90 | 0 |
| 14 | 64 | 25.0 | 0.03 (2.55) | 0.38 | 0 | 38 / 39.3 | 0.97 | 0 |
| 15 | 62 | 32.3 | 0.10 (2.88) | 0.82 | 4 | 37 / 38.6 | 0.96 | 1 |
| 16 | 62 | 27.4 | 0.37 (3.14) | 0.65 | 6 | 34 / 38.0 | 0.89 | 0 |
| 17 | 58 | 53.4 | −0.95 (2.74) | 1.48 | 1 | 43 / 35.8 | 1.20 | 0 |
| 18 | 52 | 40.4 | −0.15 (3.18) | 0.98 | 2 | 35 / 32.4 | 1.08 | 0 |
| 19 | 31 | 22.6 | 0.56 (3.31) | 0.47 | 0 | 19 / 18.9 | 1.01 | 0 |
| 20 | 29 | 13.8 | 0.59 (3.08) | 0.71 | 2 | 18 / 17.8 | 1.01 | 0 |
| 21 | 27 | 37.0 | −1.18 (1.90) | 0.95 | 0 | 20 / 16.5 | 1.21 | 0 |
| 22 | 21 | 52.4 | −0.49 (2.88) | 0.77 | 1 | 13 / 13.0 | 1.00 | 0 |
| 23 | 20 | 45.0 | −0.39 (2.85) | 0.72 | 0 | 12 / 12.4 | 0.97 | 0 |

MCID, minimum clinically important difference (arm pain at 12 months at least 50% lower than at baseline)<sup>1</sup>; N, total number of patients (4,495); NRS, numeric rating scale; SD, standard deviation.
<sup>a</sup> Expected, sum of predicted probabilities.

**eTable 5.**
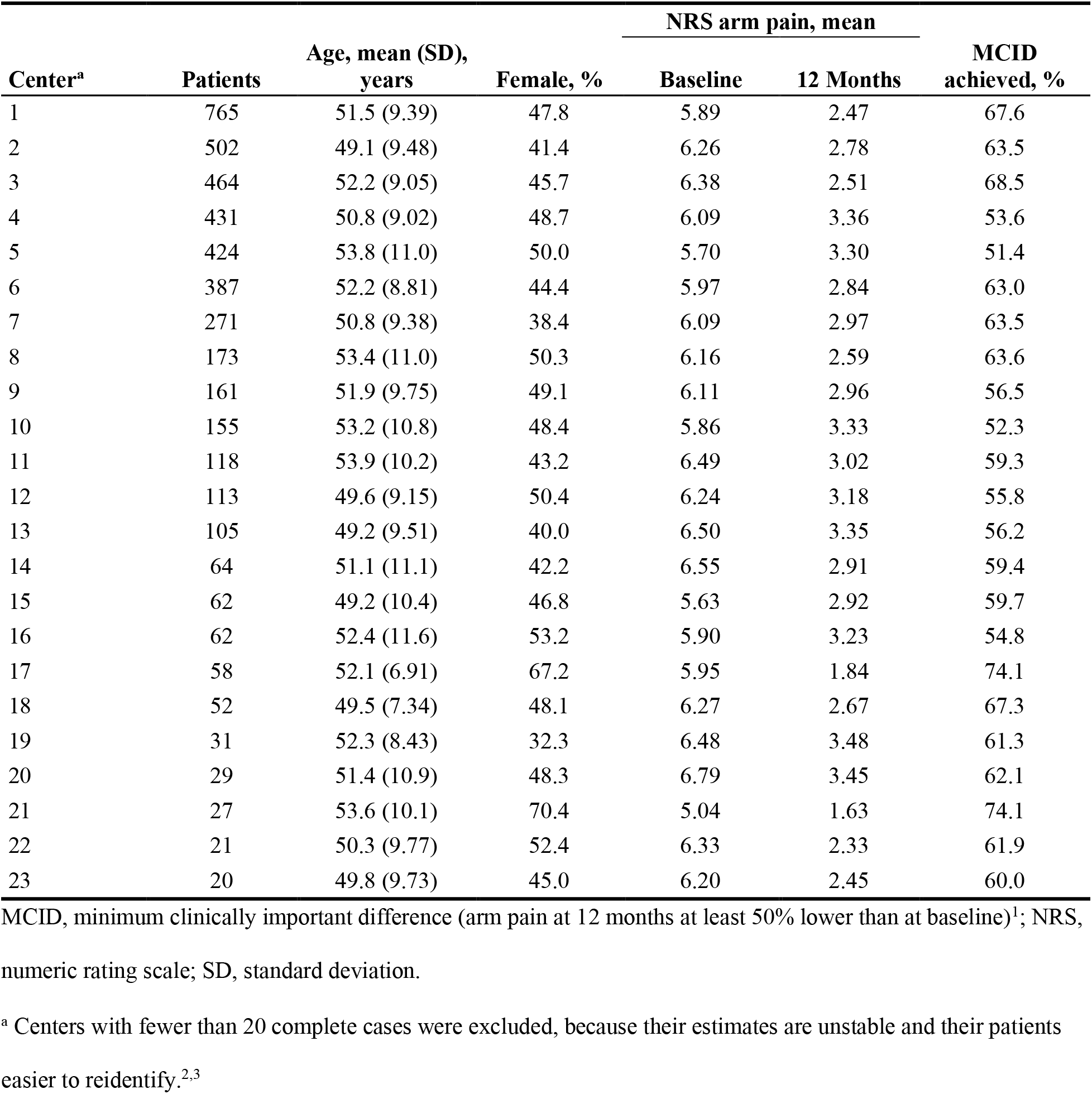
Patient Characteristics in Each of the 23 Included Centers, All With Complete Data, Ordered by Size.

|  |  |  |  | **NRS arm pain, mean** |  |  |
| **Center<sup>a</sup>** | **Patients** | **Age, mean (SD), years** | **Female, %** | **Baseline** | **12 Months** | **MCID achieved, %** |
|---|---|---|---|---|---|---|
| 1 | 765 | 51.5 (9.39) | 47.8 | 5.89 | 2.47 | 67.6 |
| 2 | 502 | 49.1 (9.48) | 41.4 | 6.26 | 2.78 | 63.5 |
| 3 | 464 | 52.2 (9.05) | 45.7 | 6.38 | 2.51 | 68.5 |
| 4 | 431 | 50.8 (9.02) | 48.7 | 6.09 | 3.36 | 53.6 |
| 5 | 424 | 53.8 (11.0) | 50.0 | 5.70 | 3.30 | 51.4 |
| 6 | 387 | 52.2 (8.81) | 44.4 | 5.97 | 2.84 | 63.0 |
| 7 | 271 | 50.8 (9.38) | 38.4 | 6.09 | 2.97 | 63.5 |
| 8 | 173 | 53.4 (11.0) | 50.3 | 6.16 | 2.59 | 63.6 |
| 9 | 161 | 51.9 (9.75) | 49.1 | 6.11 | 2.96 | 56.5 |
| 10 | 155 | 53.2 (10.8) | 48.4 | 5.86 | 3.33 | 52.3 |
| 11 | 118 | 53.9 (10.2) | 43.2 | 6.49 | 3.02 | 59.3 |
| 12 | 113 | 49.6 (9.15) | 50.4 | 6.24 | 3.18 | 55.8 |
| 13 | 105 | 49.2 (9.51) | 40.0 | 6.50 | 3.35 | 56.2 |
| 14 | 64 | 51.1 (11.1) | 42.2 | 6.55 | 2.91 | 59.4 |
| 15 | 62 | 49.2 (10.4) | 46.8 | 5.63 | 2.92 | 59.7 |
| 16 | 62 | 52.4 (11.6) | 53.2 | 5.90 | 3.23 | 54.8 |
| 17 | 58 | 52.1 (6.91) | 67.2 | 5.95 | 1.84 | 74.1 |
| 18 | 52 | 49.5 (7.34) | 48.1 | 6.27 | 2.67 | 67.3 |
| 19 | 31 | 52.3 (8.43) | 32.3 | 6.48 | 3.48 | 61.3 |
| 20 | 29 | 51.4 (10.9) | 48.3 | 6.79 | 3.45 | 62.1 |
| 21 | 27 | 53.6 (10.1) | 70.4 | 5.04 | 1.63 | 74.1 |
| 22 | 21 | 50.3 (9.77) | 52.4 | 6.33 | 2.33 | 61.9 |
| 23 | 20 | 49.8 (9.73) | 45.0 | 6.20 | 2.45 | 60.0 |

MCID, minimum clinically important difference (arm pain at 12 months at least 50% lower than at baseline)<sup>1</sup>; NRS, numeric rating scale; SD, standard deviation.
<sup>a</sup> Centers with fewer than 20 complete cases were excluded, because their estimates are unstable and their patients easier to reidentify.<sup>2,3</sup>

## eMethods. Federated Model Diagnostics

Each center computed residuals, fitted values and Cook distances locally, using the final coefficients sent by the coordinator. It returned only counts and sums per bin: the number of patients, the sum of residuals and the sum of squared residuals, by fitted value and by age group. It also returned the counts for each outcome value and the number of patients with a Cook distance above 4/N. The coordinator added these up to build the histograms, binned residual plots, calibration groups and summary statistics in **eTables 3** and **4** and **eFigure 2**. For the Hosmer-Lemeshow test, the decile cut points of the predicted probabilities were first found in a federated way from counts in fine bins (width 0.0005). Each center then returned observed and expected events per decile. Cook distance was computed with the covariance matrix from the information matrix summed over centers. Every diagnostic was also computed in the centralized analysis, and the federated and centralized results agreed to within 1.7 × 10^−15^.

**This supplementary material has been provided by the authors to give readers additional information about their work.**

